# Community-Based Burial Surveillance for Mortality Monitoring in Humanitarian Settings in Somalia: A Qualitative Assessment of Feasibility and Acceptability

**DOI:** 10.64898/2026.12.09.26369978

**Authors:** Bashiru Garba, Najib Isse Dirie, Jamal Hassan Mohamoud, Mohamed Hussein Adam, Saeed Rahman, Bilal Shikur Endris, Jaweriya Bashir Ahmed, Sabirin Abdikadir Hersi, Jennifer Palmer, Jihaan Hassan

**Affiliations:** SIMAD Institute for Global Health, SIMAD University, Mogadishu, Somalia; Faculty of Medicine and Surgery, Somali National University, Mogadishu, Somalia; Evidence for Change, Mogadishu, Somalia; Department of Public Health, Faculty of Medicine and Health Sciences, SIMAD University, Mogadishu, Somalia; Department of Global Health and Development, London School of Hygiene & Tropical Medicine, Keppel Street, London WC1E 7HT, United Kingdom; IMPACT Initiatives, Geneva, Switzerland; Department of Nutrition and Dietetics, School of Public Health, Addis Ababa University, Addis Ababa, Ethiopia

**Author notes:** **Corresponding author:** Bashiru Garba, SIMAD Institute for Global Health, SIMAD University, Mogadishu, Somalia.

**Keywords:** mortality surveillance, humanitarian crisis, Somalia, civil registration and vital statistics, Islamic burial, community-based surveillance, qualitative research

## Abstract

**Background:** Mortality is a core measure of crisis severity, yet most deaths in Somalia go unrecorded. We explored the feasibility and acceptability of burial-linked mortality surveillance in two crisis-affected towns.

**Methods:** In January-February 2026, we conducted observations at nine purposively sampled community cemeteries, six key informant interviews and six focus group discussions in Baidoa and Diinsoor, Bay region, Southwest State. Participants included burial workers, religious and community leaders, and NGO staff. Data were analysed thematically, and preliminary findings validated with community stakeholders in Diinsoor.

**Results:** No cemetery kept written burial records. Burial teams were promptly notified of most deaths, usually by telephone, and recalled names and neighbourhoods. Deaths potentially missed included stillbirths, newborn deaths, unrecovered bodies following explosions, private burials on clan or sect land and those taken to rural villages. Burials increased during drought, cholera and conflict, and details about the deceased became harder to recall. Insecurity prevented some deaths from being reported. Religious leaders considered death recording compatible with Islamic law. Acceptability depended on endorsement by elders and imams, confidentiality, free registration, tangible benefits and trusted data governance. Diinsoor participants favoured a government office and recalled a community-run drought-era death register linked to assistance with shrouds, transport and burial costs. Baidoa participants preferred neighbourhood chairs.

**Conclusions:** Burial-linked mortality surveillance appears feasible and acceptable if co-designed with burial committees and religious leaders, supported with practical resources and kept simple. It could complement surveys and facility data. Piloting in selected neighbourhoods should assess reporting completeness and reporter safety.

## BACKGROUND

Mortality is a direct indicator of a crisis’s impact on a population and of the effectiveness of the humanitarian response [1,2]. In stable settings, deaths are counted through civil registration and vital statistics (CRVS) systems. However, in many fragile and conflict-affected countries these systems are weak or absent, and most deaths that occur at home are never registered [3]. Humanitarian actors then depend on retrospective household surveys, community-based surveillance systems, facility records and statistical models, each with known gaps in timeliness, coverage or access [1,2].

In Somalia, recurrent drought, prolonged conflict, displacement, and infectious disease outbreaks have repeatedly resulted in elevated mortality. An estimated 43,000 excess deaths occurred during the 2022 drought, about half among children under five, with the highest death rates in Bay, Bakool and Banadir regions [4,5]. Most mortality data in the country come from household surveys, but these data are scarcest where state authority is weak and documenting or disseminating death figures may be politically sensitive [6]. Similarly, data from health facility records and civil registration systems is most difficult to access in areas with active conflict, health facilities are disrupted or non-functional, and humanitarian agencies have limited access [7,8]. Community-based surveillance in displacement sites has shown that deaths can be counted prospectively in Somalia, but these systems usually cover camps for displaced people rather than whole towns [9].

Burial-based surveillance offers a complementary approach. In Somali Muslim communities, washing, shrouding, praying over, and burying the dead is a shared religious obligation (*fard kifayah*) that must be carried out promptly [10]. Neighborhood teams of grave diggers, body washers, imams, and volunteers perform this duty and often learn of a death almost immediately as it occurs in the community. They are therefore well placed to report deaths, including in areas that external agencies cannot reach. Yet little is known about how these teams operate, what information they typically hold, or whether communities and religious leaders would accept a system that records the deaths.

Evidence from other humanitarian crises demonstrates the potential of burial-related information for mortality estimation. Body and grave counts were used to measure mortality among refugees in Goma in 1994, while satellite images of new graves in Mogadishu were used to estimate excess mortality during the COVID-19 pandemic [11,12]. Where burial records are systematically maintained, they can support long-term mortality surveillance. In Addis Ababa, cemetery clerks have submitted approximately 20,000 burial records annually since 2001 [13]. Weekly reporting enabled monitoring of COVID-19 levels in the city and follow-up of a systematic sample through household verbal autopsy interviews has provided information on the causes of death used to support policy changes [14,15]. In Bangladesh, cemetery registers are used for death certificates and have the potential to support mortality monitoring, although recording practices vary between cemeteries [16]. Humanitarian guidance also recognizes burial and grave counts as acceptable sources of mortality data, while acknowledging key limitations affecting underreporting in situations of unmarked or mass graves, especially where graveyards are not well-maintained or records are not centralised, and cultural or religious practices which may determine the kinds of deaths or people who are permitted burials in a particular site [17,18]. In addition to grave-counting and analysing cemetery records, people commonly involved in burials such as gravediggers, religious authorities and traditional midwives can be interviewed as part of key informant-based methods of mortality information; limitations with this method relate to informants’ networks and knowledge, and they may miss marginalized or transient groups [1,19].

This study was conducted in Southwest State, Somalia, a conflict-affected region with limited humanitarian access. We explored how deaths and burials are managed at community level; how burial-related information is currently used and could support death registration and surveillance; and whether a burial-linked mortality surveillance system would be acceptable and feasible, including its perceived risks and the conditions required for implementation.

## METHODS

### Study design

We conducted an exploratory qualitative study combining structured cemetery observations, semi-structured key informant interviews (KIIs), focus group discussions (FGDs), and a community validation meeting. It was a case study for the UK Humanitarian Innovation Hub (UKHIH) Mortality Estimation Systems Innovation Partnership, which supported national actors in Somalia, Ethiopia, and the Democratic Republic of Congo to generate and use mortality data [20].

### Study setting

The study took place in Baidoa and Diinsoor districts, Bay region, Southwest State (Figure 1). Baidoa, the state capital about 240 km from Mogadishu, hosts several hundred internally displaced persons (IDP) sites, with an estimated IDP population of 700,000, exceeding the projected district population of 547,000 in 2019 [21–23]. Most IDPs originate from rural Bay and Bakool, where non-state armed actor’s control much of the countryside [24,25], and many belong to clans not native to Baidoa. [26]. Diinsoor, a smaller rural town 110 km south-west of Baidoa, lies within a district of approximately 200,000 people (City Population, 2019). Although government-held, it has limited state presence and is surrounded by areas controlled by Al-Shabaab [27]. Humanitarian access remains restricted [28,29], and clan clashes killed 15 people in October 2025 [29]. Ongoing federal-state disputes also affect residents’ relationships to authorities in Bay Region’s towns [30]. (The East African, 2026). Both Baidoa and Diinsoor experienced some of the highest estimated death rates during the 2022 drought. Burials are organised at neighbourhood level, with cemeteries managed by local communities.

**Figure 1.**
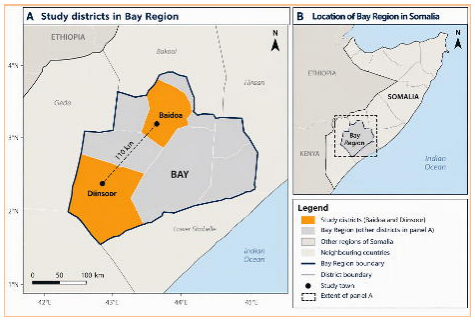
Study area. (A) Baidoa and Diinsoor districts (orange) in Bay Region, Somalia, about 110 km apart. (B) Location of Bay Region within Somalia. The dashed box shows the extent of panel A.

### Participants and sampling

We purposively sampled cemeteries and participants for maximum variation in role and setting. Cemeteries in different neighbourhoods were selected on community leaders’ advice. Key informants were identified through burial committees, religious networks and local NGO coordination structures. FGD participants were grouped by role and included community members from displaced and host communities. 62 adults took part: six key informants and 56 FGD participants in six groups (Table 1). Baidoa groups included women and men; Diinsoor groups were mainly men.

**Table 1.**
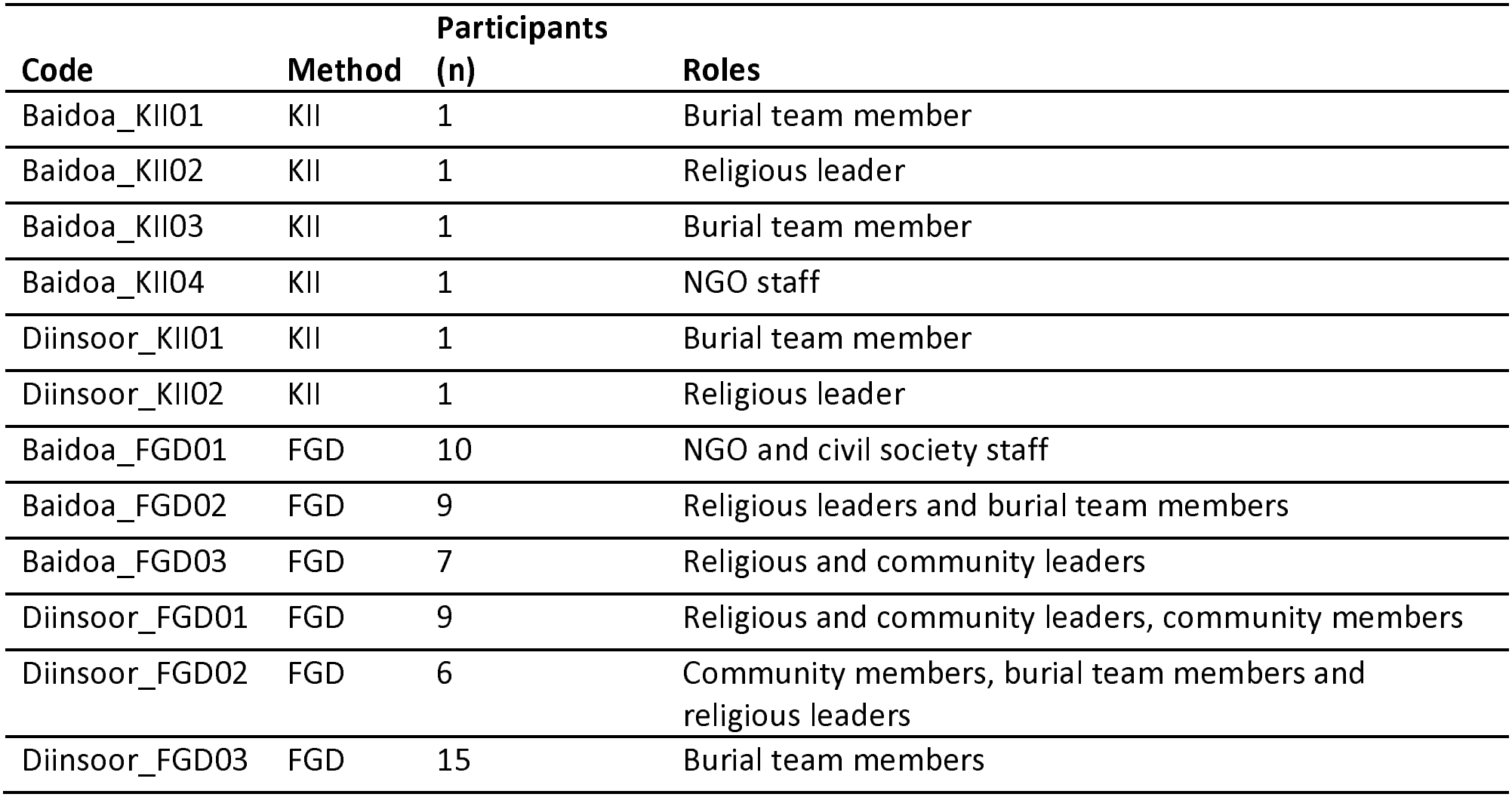
Interviews and focus group discussions.

| **Code** | **Method** | **Participants (n)** | **Roles** |
|---|---|---|---|
| Baidoa_KII01 | KII | 1 | Burial team member |
| Baidoa_KII02 | KII | 1 | Religious leader |
| Baidoa_KII03 | KII | 1 | Burial team member |
| Baidoa_KII04 | KII | 1 | NGO staff |
| Diinsoor_KII01 | KII | 1 | Burial team member |
| Diinsoor_KII02 | KII | 1 | Religious leader |
| Baidoa_FGD01 | FGD | 10 | NGO and civil society staff |
| Baidoa_FGD02 | FGD | 9 | Religious leaders and burial team members |
| Baidoa_FGD03 | FGD | 7 | Religious and community leaders |
| Diinsoor_FGD01 | FGD | 9 | Religious and community leaders, community members |
| Diinsoor_FGD02 | FGD | 6 | Community members, burial team members and religious leaders |
| Diinsoor_FGD03 | FGD | 15 | Burial team members |

### Patient and public involvement

Community members contributed to the conduct and reporting of the study but not its design. Community leaders advised on cemetery selection, and preliminary findings were validated at a meeting in Diinsoor with 12 community stakeholders (seven men and five women). Participants confirmed that the findings reflected their experiences, and their feedback informed the interpretation. Final published findings will be accessible to the public including burial committees, religious leaders and local authorities in both towns.

### Data collection

Data were collected between 12 January and 23 February 2026 by SIMAD University graduates in nursing and public health, trained in the study tools, consent, qualitative interviewing and field safety. Interviews and discussions were held in *Af Maay* or *Maxaa tiri*, according to participants’ preference.

Cemetery observations used a structured mobile checklist (Supplementary File 1) covering access and environment, layout and upkeep, grave markers, recent burials, oversight, fees, record-keeping, how attendants share information about deaths, which types of deceased people (including babies, stillbirths and migrants) and deaths (including conflict and suicides) are buried at the site, and safety. No personal identifiers were recorded. Visits usually lasted under 30 minutes, and an exit route was confirmed beforehand.

KIIs and FGDs followed semi-structured guides aligned with three research questions: burial systems and actors, the feasibility and limitations of burial-based mortality surveillance, and its potential for humanitarian action and community participation. Topics included the steps from death to burial, how burial teams are notified, what information is remembered, recorded and shared, how practice differs by type of death and during drought, outbreaks and conflict, views on death registration and its benefits and risks, who should collect, verify and use death data, and compatibility with Islamic values. KIIs lasted 23 to 52 minutes and FGDs 46 to 90 minutes. All sessions were audio-recorded. Fieldwork in Diinsoor ended early because of armed clashes.

### Transcription and translation

The trained researchers transcribed the audio recordings from *Maay* into *Maxaa tiri*. Two team members fluent in Somali and English (JBA and SAH) translated the transcripts into English. Transcripts were de-identified before being entered into Dedoose software for coding. Translated transcripts were used for analysis, and quotations were checked against the Somali transcripts before inclusion.

### Data analysis

We used thematic analysis [31,32]. After reading all transcripts in full, we developed an initial coding framework from the three study questions and added codes inductively. Codes covered burial roles and practice, notification and information flows, record-keeping, change during crises, governance, trust, Islamic interpretations, risks and outbreak adaptations. Coding drew on the translators’ close knowledge of the transcripts, and a second researcher independently reviewed codes and themes, with disagreements resolved by discussion. We compared patterns between towns and actor groups, triangulated them with the cemetery observations, and summarised observation data as counts by town.

We presented preliminary findings to a community meeting in Diinsoor attended by 12 people (seven men and five women), including burial team members, religious and community leaders, and community members. Participants were asked whether the findings matched their experience and what a recording system would need, and their feedback was used to refine the interpretation.

### Author reflexivity

Data were collected by Somali graduates who spoke the local dialects, which helped build rapport with burial teams and religious leaders. The analysis was led by BG, JH, and MHA. JH and MHA are Somali researchers with fieldwork experience in the study region, strengthening interpretation of the data within local social, religious, and security contexts. BG, a non-Somali epidemiologist working in Somalia, relied on English translations; Somali co-authors contributed to translation and reviewed the coding to reduce the risk of misinterpretation.

### Ethical considerations

The Human Research Ethics Review Committee of the SIMAD Institute for Global Health, SIMAD University, approved the study (Ref: 0002/SU/SGHt-IRB-027-11-2025). Participants provided verbal informed consent in their preferred language, which was audio-recorded at the start of each interview or focus group discussion. Some key informants provided written informed consent. Confidentiality was maintained through coded transcripts, removal of identifying details from quotations, and masking of names on grave markers in photographs.

## RESULTS

### Cemetery observations

All nine cemeteries were community cemeteries, open to displaced people and outsiders, and charged no fees (Table 2; site-level results in Supplementary File 2). None kept written burial records. Recent burials were visible at every site, within days at seven cemeteries and weeks at two. In eight of nine cemeteries, attendants said they only discussed deaths with the deceased’s extended family and close community members; at one Baidoa site they also informed clan elders.

**Table 2.** Characteristics of observed cemeteries, by town (number of cemeteries)

| **Characteristic** | **Baidoa (n=5)** | **Diinsoor (n=4)** |
|---|---|---|
| Community cemetery, open to displaced people and outsiders, no fees | 5 | 4 |
| Permission needed to enter | 5 | 0 |
| Single cemetery caretaker present | 5 | 0 |
| Attendant declined to give name | 4 | 0 |
| Oversight body | Mosque 5 | Municipality (3), none (1) |
| Upkeep | Poorly maintained 5 | Overgrown 3, poorly maintained 1 |
| Graves in organised rows | 1 | 3 |
| Separate section for children | 0 | 3 |
| Grave markers | None 2, stones 1, names on stones 2 | Stones 3, names 1 |
| Written burial records kept | 0 | 0 |
| Burials within previous days visible | 4 | 3 |
| Attendant discusses deaths with close community members only | 4 | 4 |
| Stillbirths reported to be handled differently | 0 | 2 |
| Conflict, suicide and accident deaths buried; no group excluded | 5 | 4 |

Management differed between towns. In Baidoa, each cemetery had a designated caretaker overseen by a mosque. The caretaker or local administration granted permission to enter, whether for burial or grave visits, and the administration allocated burial plots, managed land donated as *waqf* and resolved land disputes. In four of five Baidoa sites the attendant declined to give his name. Diinsoor cemeteries had no caretaker; three were overseen by the municipality and one by ‘no one’, and no permission was needed to enter any of them. Three of four Diinsoor cemeteries had graves in organised rows and a separate children’s section, compared with one of five and none of five in Baidoa. Graves were usually marked with stones, sometimes with names; two Baidoa sites had no visible markers (Figure 2).

**Figure 2.**
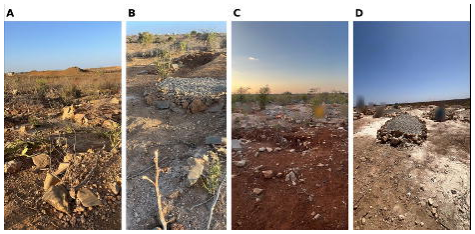
Community cemeteries in the study towns. (A) Unmarked and overgrown graves outlined only by loose stones. (B) A recent grave lined with stones and covered with gravel. (C) Graves with painted name markers. (D) Rows of gravel-covered graves with concrete markers.

### Findings from interviews and focus group discussions

#### Burial is a neighborhood duty carried out by organized teams

Burial land was often donated as *waqf* or bought through neighbourhood contributions, and some cemeteries had reached capacity. In both towns, participants described burial as a shared religious obligation. In a Baidoa discussion with grave diggers, washers (who wash and shroud the body, typically of the same sex) and an imam, one participant explained: “When a person dies, there are four obligations upon Muslims present at the location… When a person dies, the body must be washed, shrouded, prayed over (funeral prayer), and then buried” (P3, Baidoa_FGD02-Burial stakeholders). Volunteer neighbourhood burial committees organised this duty. A community leader described how the committee responds to a death:

> “This includes the burial committee, which has a chairperson and a vice-chairperson. The chairperson… is the one called, and he then calls the youth… Someone might be in the middle of their own work or personal tasks when they get the call; they leave their work and come immediately to participate in the burial” (P5, Baidoa_FGD03-Religious and community leaders).

Asked whether members were paid, he replied: “No, these are people donating their physical labor as an act of charity.” Teams of four to eight shared the work. In Diinsoor, volunteer and paid arrangements existed side by side:

> “In some places there are organized groups that handle burials. In other cases, families in the neighborhood help each other, out of brotherhood and kinship. There are also groups that work together and are paid to dig graves” (P4, Diinsoor_FGD02-Community and burial stakeholders).

### Deaths are widely known but rarely recorded

Families generally notified burial teams by telephone or in person. A burial team member in Baidoa described the notification process:

> “When someone dies, the family informs us. They contact us and tell us that a death has occurred. When I receive that information, I pass it on to the [other] youth [on the burial team …] so that burial arrangements can be made” (Burial team member, Baidoa_KII01).

Lack of airtime, unavailable messengers or insecurity sometimes delayed notification but teams generally learned of deaths quickly.

Information about the notified deaths was held only in burial teams’ memories:

> “No, currently we do not keep records. However, we may know the person’s name and the neighborhood where they died, but there is no system that allows us to track the exact year or maintain formal records” (Burial team member, Baidoa_KII01).

A religious leader in Diinsoor gave a similar account and saw no need to change it: “No, I do not write anything down. I just remember it… We do not need written records, because I am personally involved and remember it” (Religious leader, Diinsoor_KII02). Cemetery caretakers also did not keep records:

> “They can’t provide those numbers because people are brought there and buried every single day; the total count isn’t tracked. There is no one currently guarding or monitoring the cemeteries. The graveyards are just open spaces where people bring the dead and then leave” (P2, Baidoa_FGD01-NGO and civil society representatives).

Recording that did exist was done by families or for other purposes. In Diinsoor, community members described relatives noting deaths on phones and writing names and dates on grave markers. Apart from oral accounts, the only written record that most funerals produced was a book of condolence contributions, kept by one community member during the gathering:

> “One person collects contributions and sits in one place with a book and a pen. Then each person contributes about two dollars as a community contribution” (P1, Diinsoor_FGD02-Community and burial stakeholders).

These books list the people who contributed and the amounts they gave, not the burial itself, and participants did not describe a single ledger maintained across funerals. However, because a book is opened for an individual funeral, contribution records, where they are kept, could serve as a supplementary source for identifying community burials not captured through other channels.

Formal registration was reported to be limited to hospital settings. A Diinsoor burial attendant said:

> “There was a time when the country had a government and deaths were registered. But now I have not seen anything being registered, except for those who die in hospitals… nobody registers people who die in the neighborhoods” (P6, Diinsoor_FGD03-Burial attendants).

### More deaths, less information during crises

Under normal conditions, burial teams generally knew basic details about the deceased such as a name and neighbourhood but rarely documented them. As the workload rose during crises, details may be shared less often and were harder for teams to recall. A Diinsoor grave digger explained:

> “During times such as cholera outbreaks or drought, there is hardly any opportunity to pause. During those times, the information decreases. There is little detailed information; once a person is buried, the process simply continues to the next case” (Burial team member, Diinsoor_KII01).

During heightened insecurity, some deaths were never reported to burial teams at all, because families were too afraid to move or to leave the areas where they were sheltering. A religious leader in Diinsoor explained that during conflict “there is fear and people are constantly fleeing,” or that “people tend to hide or avoid movement.” Asked whether this meant information became limited, he replied: “Yes, sometimes we only hear about two or three deaths, because people are afraid” (Religious leader, Diinsoor_KII02). The fate of these bodies was not established, but participants elsewhere described private family burials, collective burials during conflict and transfer to villages of origin, which may bypass local burial teams.

In both crisis and non-crisis times, burials teams held little information about the causes of death. Sometimes even families did not have good information: “a dead person is brought back from the hospital, without being told what disease the person had” (P2, Baidoa_FGD01-NGO and civil society representatives).

### Some deaths are buried differently or outside the cemetery

Within the main cemeteries, burial teams said they buried everyone in their area. A religious leader in Baidoa stated:

> “Whoever dies in that neighborhood or the zone we are responsible for, the burial committee will stand up for them. No one is excluded based on tribe, ideology, or differing creed. Whether they are IDPs or not… we stand together and bury them without any discrimination or segregation whatsoever” (P2, Baidoa_FGD03-Religious and community leaders).

Participants nonetheless described several groups of deaths handled differently, which a cemetery-based mortality surveillance system could miss or misclassify. The first was stillbirths and newborns. A religious leader in Diinsoor explained: “If a newborn baby or a fetus dies, the body is not washed ....” (Religious leader, Diinsoor_KII02). Two of the four Diinsoor cemeteries reported that stillbirths, neonatal and infant deaths (deaths before 120 days of age) were sometimes buried at home. A participant at the validation meeting added that such deaths at home often go unreported. The second was deaths from explosions and armed fighting, when the body cannot be found. When fighting caused many deaths at once, bodies were sometimes buried together: “If many people die in war, they are buried together in one place; we cannot make a separate grave for everyone unless the family buries them privately” (Burial team member, Baidoa_KII03).

The third was burials in separate grounds owned by clans or religious groups, or outside the study towns. In the Baidoa NGO discussion, a participant explained: “There are people who say that this land belongs to a certain clan, and no one who is not from that clan can be buried there. Such places exist in several locations, and they are owned separately” (P1, Baidoa_FGD01-NGO and civil society representatives). The same group described *Takfir*, a small, socially insular religious group (International Crisis Group, 2005) that acquired its own burial land and held funerals mainly among members sharing its beliefs, rather than involving the wider community. An NGO staff member also described discreet burials in which the circumstances of death stayed undisclosed, and sometimes a body might be taken to the village of origin for social reasons or to aid discretion:

> “In some cases, people do not ask questions and the burial proceeds quietly without discussion, even if the person died due to violence or other causes, which may remain hidden… if someone dies, the body may be taken back to their village for burial” (NGO staff, Baidoa_KII04).

### Religious acceptance and perceived value of recording deaths

Religious leaders in both towns saw no religious objection to recording deaths. In a Diinsoor discussion with imams, clan leaders and community members, a religious leader separated the religious duty of burial from registration:

> “Sharia does not negate recording the person’s name, age, date of birth, date of death, and cause of death. If this is recorded and the purpose is for the government to address issues later, Sharia does not object to it… Death registration is not part of the religious burial obligations… However, if it is registered, Islamic Sharia does not have any problem with it” (P2, Diinsoor_FGD01-Religious and community leaders).

Baidoa religious leaders went further and gave Islamic reasons for keeping records, linked to inheritance and the protection of orphans:

> “Islam does not oppose actions that serve the public interest and protect the future of the community. For example, when a person dies, they may have left property behind. If people are unaware of this, that property could be lost… obtaining that information becomes important so that the inheritance and the children can be protected” (P1, Baidoa_FGD03-Religious and community leaders).

The same group suggested that the Ministry of Religious Affairs should advise on religious aspects of registration. Participants also saw practical uses for the data. An NGO participant in Baidoa linked death records to planning for the next dry season:

> “If deaths are registered including the causes of death and how people died especially during the period when deaths are most severe… then when the same season comes again the following year, for example when rainfall is low, the previously collected data can be used… Then aid organizations or the government can use that information for prevention, so that what happened before does not happen again” (P3, Baidoa_FGD01-NGO and civil society representatives).

Others cited tracking population size and stopping the names of dead people from being used to claim aid.

Support for deaths recording was not always immediate or unanimous in FGDs. In the Diinsoor burial attendants’ discussion, one participant rejected registering deaths that had occurred long ago: “If today someone says the dead are being registered, I personally will not accept it…” (P10, Diinsoor_FGD03-Burial attendants). Another participant answered him directly: “I think there is benefit in it and no harm… Right now, there are people dying of hunger in Diinsoor, and nobody knows about it” (P11, Diinsoor_FGD03-Burial attendants).

### Conditions under which communities would accept death recording

Participants expected resistance if registration were introduced without preparation and set out several conditions for acceptance.

- *Addressing suspicion and respecting bereavement:* Participants expected people with recent losses to need information on why written data was being collected and warned against approaching families in the first hours of grief. A Baidoa religious leader cited a proverb: “A person who reminds you of your long-dead father is [likened to] someone choosing a fight with you” (P1, Baidoa_FGD03-Religious and community leaders).
- *A recognized authority:* Diinsoor participants wanted a visible government office, but one that worked with elders. Baidoa participants were more cautious about the state’s role and saw the local neighborhood chair as a more trusted route: “If the process goes through the chairman’s side, data collection can be done easily and in large amounts. If people are told to go through the government directly or through another method, they might feel fear or suspicion” (P2, Baidoa_FGD01-NGO and civil society representatives).
- *Elders and imams first:* Elders would decide whether the community accepted a system, and others would follow their lead.
- *Consent and confidentiality:* Relatives’ agreement was needed before details were shared, and names had to be protected.
- *No cost and a tangible benefit:* Participants feared fees and tied acceptance to practical help, including healthcare: “if people are told that death registration requires money, that would be a burden… both the rich and the poor should have equal access, and the government should provide the service” (P9, Baidoa_FGD01-NGO and civil society representatives).
- *Safe reporting of conflict-related deaths:* Participants stressed protecting data collectors, particularly when reporting combatant deaths, as opposing groups may conceal casualties: “Two opposing sides each want to hide their losses; they refuse to allow the correct result of their casualties to be reported… If you report their actual numbers, your physical safety is in danger” (P1, Baidoa_FGD03-Religious and community leaders). Participants did not identify comparable risks in reporting civilian casualties.

Where these conditions were met, burial actors were willing to take part and asked for simple tools and training. A Diinsoor burial team member said that organisations seeking death data “should support us by providing notebooks and pens so that we can record death information” (Burial team member, Diinsoor_KII01). Validation participants in Diinsoor agreed, if recording did not delay burial, and recommended involving women, traditional birth attendants and community health workers to capture deaths at home.

### Past experiences of recording deaths and adapting burial practices

Diinsoor participants described a drought when every death in the town was recorded. A local authority registered deaths while paying for shrouds, porters and grave digging:

> “During a severe drought, people were dying in this town of Diinsoor, and everyone who died was being registered; even their shroud was provided… More than 30 people a day were dying in this town, and every death was reported. The community saw no problem with registration” (P5, Diinsoor_FGD03-Burial attendants).

Burial practice also changed during outbreaks, which showed that teams could adapt when given guidance. A member of the Baidoa burial team described COVID-19 precautions: “During burial, gloves were used, and those performing the burial wore special clothing, because if the disease came into contact with the body, it could spread… There were guidelines and public awareness campaigns” (P1, Baidoa_FGD02-Burial stakeholders). Fear of infected bodies also deterred some grave diggers: “When people heard that someone died from such an illness, some were afraid to enter the grave to bury the body and would step far back. Only someone brave or experienced would agree to handle the burial” (P4, Baidoa_FGD03-Religious and community leaders).

## DISCUSSION

As is the custom in Somalia, burial teams in Baidoa and Diinsoor were generally notified of deaths within hours, however, information about the deaths remained largely in memory rather than in written records. Religious leaders considered death recording compatible with Islamic law, while acceptability depended on trusted data governance, endorsement by elders and imams, confidentiality, free registration and tangible community benefits. Potential gaps in cemetery-based reporting included stillbirths and neonatal deaths buried at home, unrecovered bodies following explosions, burials on private clan or religious land or in rural villages, and deaths whose circumstances families sought to conceal.

Our findings agree with work in two non-crisis affected areas, Addis Ababa and urban Bangladesh, showing that burial is a dependable point at which deaths can be counted. Addis Ababa cemetery clerks have completed a form for every burial since 2001, and these records have supported mortality monitoring for more than two decades [13]. Burial teams in Baidoa and Diinsoor hold similar knowledge and are notified of deaths just as quickly, but nothing is written down. One likely reason is how cemeteries are managed. In Addis Ababa, churches, mosques and the municipality run the cemeteries, and their staff keep records as part of the job [13]. In Bangladesh, the need for death certificates for inheritance, land claims and welfare drives record-keeping, yet only state-run cemeteries kept formal registers, while family and community cemeteries kept little or none [16]. In our setting, cemeteries are free, sit on community or *waqf* land and are run by volunteers, and no institution that handles land claims asks families to prove a death. The urban communities we researched in Somalia appeared willing for deaths to be recorded, but lacked a system- a simple tool, a place to send the information and someone to receive, analyse and act on the data to demonstrate the system’s usefulness. Burial actors asked for notebooks, pens and airtime rather than complex systems. Elsewhere, recording was set up quickly when supported: during the 2014 Ebola epidemic in Sierra Leone, cemetery management and burial documentation were strengthened within weeks [33]. In Bangladesh and Addis Ababa, simple paper-based cemetery records were later digitised, used to estimate excess mortality during COVID-19 and used to trace families for verbal autopsy [34–36]. Recording would not be entirely new here either. The condolences ledger kept at many Diinsoor funerals shows that writing is already part of the burial process, and the famine-era register participants described suggests that whole-town recording has been done before when linked to practical help.

Burial-based counts would complement, rather than replace, other mortality estimation methods. Satellite counts of new graves in Mogadishu and Aden detected sharp increases in burials during COVID-19, consistent with participants’ accounts of increased burials during outbreaks and drought [12,37]. However, collective burials and unrecovered bodies following explosions suggest that grave counts may underestimate deaths during severe crises. This pattern has precedent in the study area. In another recent study, residents of Baidoa described how many of those who died during the 1991-1992 famine were buried in mass graves, at a time when burial teams themselves were often too weak to dig more individual graves (Edle Ali, 2026). Comparative accounts from famines elsewhere similarly describe funeral practices eroding as famine deepens, with unclaimed bodies, mass graves and mourning rites left undone (Lentz, 2026). Burial logs could capture the number of individuals per grave, age group and sex, while satellite imagery and key informant methods could help assess reporting completeness. Obituary notices published on social media during outbreaks elsewhere have served as another complementary form of mortality data [38], but are not common in Somalia. Cemetery records could also inform modelled mortality estimates and complement community-based surveillance already tested in Somalia [5,6,39]. Unlike Addis Ababa, where reporting gaps mainly concern burials outside the city and non-residents buried within it [13], participants in Baidoa and Diinsoor described declining information during outbreaks and drought, and unreported deaths during insecurity. This reinforces earlier observations that mortality data become scarcer as crises intensify, particularly where access constraints and political sensitivities influence which deaths are counted [2,6]. Stigma and the social meaning surrounding some kinds of deaths may add to this. In Sudan and South Sudan, shame surrounding famine deaths can discourage families from reporting them while poverty may mean children, especially, do not receive funerals, leaving such deaths largely invisible [40]. Burial-based surveillance may therefore disproportionately underestimate mortality peaks rather than miss a constant proportion of deaths, an important consideration when interpreting trends.

Participants identified stillbirths and neonatal deaths as potential gaps in cemetery-based reporting, particularly in Diinsoor. These deaths were reported to sometimes omit ritual washing and involve burial at home. Similar practices have been documented in Uganda and Ethiopia, where cultural beliefs, discreet burials and different funeral rites contribute to the underreporting of perinatal deaths [41–43]. The reasons differ, however. In Uganda, silence around stillbirth was linked to grief, stigma and beliefs about the grave. In our setting, participants explained it through Islamic jurisprudence, under which a fetus or stillborn (before 120 days of age) does not receive the full rites [44]. The effect on data is the same: these deaths are least likely to reach the people who would record them. Any cemetery-based mortality surveillance system should therefore also consider partnership and triangulating data with traditional birth attendants, women’s groups and community health workers who could report deaths and burials that happened at home, and hospital records could cover facility deaths.

Participants wanted burial teams to generate data but another institution to hold and analyse the data, consistent with humanitarian guidance on clear data ownership and links to decision-makers [17,18]. While Diinsoor participants favoured a government office, possibly viewing formal recognition as a source of protection and legitimacy, those in Baidoa placed greater trust in neighbourhood chairs and clan elders, perhaps reflecting the town’s more complex security environment. Community-based mortality and nutrition surveillance in Banadir similarly relied on trusted local structures [9]. A single national design is therefore unlikely to suit every setting. Burial committees could record deaths and submit summaries to a district focal point, with data governance adapted to local dynamics of trust. Participants’ concerns about reporting conflict deaths reinforce earlier findings on the political sensitivity of mortality figures in Somalia and the risks associated with documenting violent deaths [2,6]. Reporting should therefore focus on counts and basic characteristics without attributing deaths to conflicting parties, protect reporters’ identities and allow information to be withheld when reporting is unsafe. Participants also linked acceptance to practical support, including shrouds, transport, burial tools, water for washing bodies and assistance for poor families. This echoes the Bangladesh experience, where registration facilitated access to certificates and entitlements, and the famine-era register in Diinsoor, which was linked to practical assistance. However, unlike Bangladesh, where families sometimes faced informal payments and relied on brokers [16], participants insisted that registration remain free. Linking registration to benefits may encourage reporting but could also incentivise over-reporting, requiring verification. Given the existing burden on volunteers and poorly paid grave diggers, adding reporting responsibilities without adequate support is unlikely to be sustainable.

## Strengths and limitations

This study combined observations, interviews and group discussions across two contrasting towns, including a hard-to-reach district. Diverse stakeholder perspectives enabled triangulation, while preliminary findings were validated with community representatives. Armed clashes curtailed fieldwork in Diinsoor, and community validation was not conducted in Baidoa. Women were under-represented, potentially limiting insights into home deaths, particularly among newborns. Brief or partially inaudible interviews, translation from *Maay* through *Maxaa tiri* into English, and social desirability bias may have affected findings, although divergent views were actively explored. Findings are from two towns with community-run cemeteries and may not reflect settings with different burial arrangements.

## Conclusions

Neighbourhood burial teams possess valuable knowledge of community deaths, but this information is neither systematically recorded nor linked to health or civil registration systems. Death recording was generally considered compatible with Islamic principles, with acceptance dependent on endorsement by elders and imams, confidentiality, free registration, tangible community benefits and trusted data governance. Simple burial logs maintained by local committees could complement surveys, facility records, satellite imagery, key informant-based methods and mortality modelling in crisis-affected Somalia. Pilot implementation should assess reporting completeness, disruptions during crises and the safety of those collecting data.

## Abbreviations

COREQ: Consolidated Criteria for Reporting Qualitative Research
CRVS: civil registration and vital statistics
FGD: focus group discussion
IDP: internally displaced person
KII: key informant interview
NGO: non-governmental organisation
UKHIH: UK Humanitarian Innovation Hub
WASH: water, sanitation and hygiene

## DECLARATIONS

### AI declaration

The authors used Claude for language editing and grammar, for literature searching and locating reference materials, and for organising a quote bank from the Dedoose extraction. They used Microsoft Copilot to generate the map of the study location. They occasionally used Google Translate and generative AI tools (Gemini and ChatGPT) to produce draft translations, then checked and corrected each draft against the Somali transcript. The authors reviewed and revised all AI-assisted output, verified all references and quotations against the original sources, and take full responsibility for the manuscript’s accuracy and integrity.

### Ethics approval and consent to participate

The study was approved by the Human Research Ethics Review Committee of the SIMAD Institute for Global Health, SIMAD University, Somalia (Ref: 0002/SU/SGHt-IRB-027-11-2025). All participants gave verbal informed consent, which was audio-recorded. The study was conducted in line with the Declaration of Helsinki.

### Consent for publication

Not applicable.

### Availability of data and materials

De-identified transcripts and the cemetery observation dataset are available from the corresponding author on reasonable request, subject to approval by the SIMAD Institute for Global Health ethics committee, because of the sensitivity of the setting.

### Authors’ contributions

BG, JH, and NID, conceived the study. BG, NID, and JH designed the study and tools with support from JP. MHA, JHM, JH and BG supervised data collection. JBA and SAH translated transcripts. BG analysed the data, and JH reviewed the analysis. BG drafted the manuscript. All authors reviewed and approved the final manuscript.

## Acknowledgements

We thank the burial committees, grave diggers, religious leaders, community members and NGO staff who gave their time, and the data collectors and transcribers (Hodan Abdulkadir Bulle, Nuur Shegow, Abdihakim Mohamed Abdi, Isse Mohamud, Hawa Hamid). We thank the members of the Mortality Estimation SIP consortium led by IMPACT Initiatives for their support.

